# Prenatal Exposure to Ambient Fine Particulate Matter and Antibiotic Dispensing for Infant Respiratory Infections: A National Birth Cohort Study

**DOI:** 10.64898/2026.12.04.26369666

**Authors:** Selin Akaraci, Marianna Riccio, Amal Rammah, Bianca De Stavola, Steve Cunningham, Ai Milojevic, Pia Hardelid

**Affiliations:** Environmental Child Health Research Group, UCL Great Ormond Street Institute of Child Health, London, United Kingdom; Department of Public Health and Infectious Diseases, University of Rome La Sapienza, Rome, Italy; Department of Child Life and Health, Institute of Regeneration and Repair, University of Edinburgh, Edinburgh, UK; School of Geosciences, University of Edinburgh, Edinburgh, UK

**Author notes:** corresponding author UCL Great Ormond Street Institute of Child Health, 30 Guilford Street, WC1N 1EH, London, United Kingdom. co-first authors (Selin Akaraci, Marianna Riccio).

**Keywords:** air pollution, pregnancy, infancy, antibiotics

## Abstract

**Background:** Prenatal exposure to air pollution may influence respiratory health and consequent antibiotic use in infancy. Therefore, we investigated the association between prenatal fine particulate matter (PM_2_._5_) exposure and antibiotic dispensing during the first year of life.

**Methods:** We constructed a population-based cohort through linkage of administrative health and environmental datasets, including all singleton children born in Scotland between 2009-2018. Annual mean PM2.5 levels were assigned to the maternal postcode at delivery and weighted by the number of pregnancy months falling within each year. Logistic and negative binomial regression models were used to estimate associations of exposure with amoxicillin and phenoxymethylpenicillin dispensing.

**Results:** The final analytical cohort comprised 524,710 births. Per 1-IQR increase in PM_2_._5_, the aORs and aIRRs were 1.13 (95% CI: 1.12-1.14) and 1.11 (95% CI: 1.10-1.12) for amoxicillin, and 1.17 (95% CI: 1.13-1.21) and 1.19 (95% CI: 1.14-1.23) for phenoxymethylpenicillin, respectively.

**Conclusions:** We found that prenatal PM_2_._5_ exposure was associated with increased dispensing of both antibiotics, underscoring the benefits of reducing PM_2_._5_ exposure for limiting antibiotic use in early life, as well as for promoting respiratory health.

## 1. Introduction

Respiratory tract infections (RTIs) are a major cause of illness and death in children younger than five years globally and encompass conditions including pneumonia, otitis, bronchitis and bronchiolitis (1,2). They are particularly common in infancy, as respiratory and immune systems are still developing (3). Infections occurring during this period have been associated with impaired lung growth, recurrent wheeze, and an increased risk of asthma later in childhood (4,5), underscoring the importance of identifying modifiable determinants of RTIs susceptibility.

Ambient air pollution is widely recognized as a major environmental determinant of health (6), with substantial implications for respiratory morbidity (7). World Health Organization (WHO) estimates indicate that nearly 99% of people live in areas exceeding air quality guidelines, highlighting this ubiquitous determinant’s relevance to the global disease burden (8). Prenatal exposure to air pollutants, including fine particular matter (PM_2_._5_), is increasingly regarded as occurring during a critical window of vulnerability (9). It can adversely affect fetal and infant health by impairing lung development and immune maturation, restricting fetal growth, and increasing the risk of adverse birth outcomes such as low birth weight (BW) and preterm birth (10–13). These alterations may, in turn, increase susceptibility to respiratory morbidity during the first year of life (14). Previous reviews have reported associations between prenatal air pollution exposure and impaired respiratory function, wheezing/asthma, and increased susceptibility to respiratory symptoms in early life (15–17).

RTIs are also a major indication for antibiotic prescribing in children across both primary and secondary care settings (18–20). Despite declines in antibiotic prescribing in several high-income countries over the last decade, with substantial geographic variation reflecting stewardship efforts and changing clinical practice, dispensing remains common in early childhood (21–25). Antibiotic use in early life is therefore of public health relevance, both because inappropriate prescribing contributes to antimicrobial resistance and a consequent substantial economic burden (26), and because early-life antibiotic exposure has been associated with subsequent adverse health outcomes, including asthma, allergies, and alterations of the gut microbiome (27–29).

While some evidence suggests that prenatal exposure to air pollution is associated with childhood respiratory infections (30,31), findings remain heterogeneous. Moreover, evidence on the association between prenatal air pollution exposure and antibiotic dispensing during infancy is limited (32), underscoring the need for research that would inform integrated environmental and public health interventions for reducing antibiotic prescribing. In Scotland, RTIs represent a substantial burden during infancy (33), with overall acute respiratory infection hospitalization rates estimated at 40.7 per 1,000 child-years (34). Antibiotic use is also common in infancy, with dispensing rates among children younger than one year estimated at 532.7 prescriptions per 1,000 child-years (35). Linked national maternity, hospital, prescribing, and environmental data in Scotland enable population-level investigation. We therefore examined whether prenatal exposure to PM_2_._5_ was associated with respiratory tract infections, specifically focusing on antibiotic dispensing in the first year of life.

## 2. Materials and Methods

### 2.1 Data sources

We used a birth cohort linking administrative health datasets from Scotland. The cohort spine consisted of birth registration records, which had been linked to death registration records and maternity records (Scottish Morbidity Record-02; SMR02).

Antibiotic dispensing data were obtained from the Scottish Prescribing Information System (PIS) dataset (36); PIS serves as the data source including medicines, prescribed and dispensed in community pharmacies in Scotland. These prescriptions are written by either general practitioners, or other authorised prescribers (e.g. nurses and dentists).

As described elsewhere (37), the linkage of databases was performed deterministically by the National Health Service (NHS) Scotland, using the Community Health Index (CHI) number, a unique identifier assigned to individuals at birth and used consistently within National Health Service Scotland databases. The electronic Data Research and Innovation Service (eDRIS) further derived longitudinal postcode records for children in the cohort and their mothers, using the CHI register, which includes information on current and past addresses used in NHS-related communications for all individuals registered with the Scottish NHS.

Modelled annual background PM_2.5_ concentrations from atmospheric chemistry transport models for a 1x1 km grid across Scotland were obtained from Department for Environment, Food and Rural Affairs (DEFRA) open access data (38). These data have been frequently used in studies previous studies in the UK (11, 39). We mapped the 1x1km grids to the nearest postcode centroid for each postcode in Scotland. The PM_2.5_ data at postcode level were then linked to the mothers’ postcode records at delivery using the postcode records from the CHI register by eDRIS. We accessed the linked, depersonalised datasets via a national Trusted Research Environment.

### 2.2 Study population

We included singleton children born in Scotland between January 2009 and December 2018 to Scottish resident mothers. The study was conducted within the PICNIC project (Air Pollution, housing and respiratory tract Infections in Children: NatIonal birth Cohort) (37), which links national administrative maternity, hospital, prescribing, and environmental datasets for child health research. Infants with a BW <500 g or born before 24 completed weeks of gestation were excluded, as these characteristics may be indicative of stillbirth. Infants were followed from birth until 1 year of age, death, or migration out of Scotland, whichever occurred first, requiring a minimum follow-up of 1 day for final inclusion. We excluded infants with missing data for any covariates included in the analytical models.

### 2.3 Study Variables

#### Outcome variables

Amoxicillin and phenoxymethylpenicillin dispensed in community were selected as outcomes: they are recommended by UK National Institute for Health and Care Excellence (NICE) guidance (40, 41) as first-line therapies for common paediatric bacterial RTIs, including community-acquired pneumonia and streptococcal tonsillitis. They are the most commonly used antibiotics in Scotland for the treatment of bacterial respiratory infections (42). Moreover, in Scotland, primary care has traditionally accounted for the majority of antibiotic prescribing (43). Although both antibiotics have multiple licensed indications, evidence from UK primary care studies suggests RTIs are the most common reason for community antibiotic prescribing among children under 5 years of age (35,44–46). We therefore used amoxicillin and phenoxymethylpenicillin dispensing as population-level proxies for RTIs during infancy.

Our primary outcomes were the odds of at least one dispensed amoxicillin course, and the number of dispensed amoxicillin courses during infancy; secondary outcomes were the corresponding measures for phenoxymethylpenicillin. For each antibiotic, we therefore defined: (1) a binary indicator of one or more dispensed courses during follow-up; 2) the total number of courses dispensed during follow-up. Each PIS dispensed entry was treated as a separate course, excluding duplicates defined as the same antibiotic dispensed to the same child within the same week.

#### Exposure assessment

We calculated annual average PM_2.5_ concentrations for the mother’s residential postcode at the time of delivery to estimate prenatal exposure. For each child in the cohort, we assigned PM_2.5_ exposure by weighting the modelled annual values according to the number of months in each calendar year that fell within the pregnancy period. If both conception and birth occurred within the same year, we used the annual average for that year, applying it to the relevant months of the pregnancy. If the pregnancy spanned across two calendar years, we calculated the average PM_2.5_ for the two years, weighted by the number months that occurred in each year.

#### Covariates

Study covariates included calendar year of birth (2009–2018), gestational age (preterm, <37 weeks; term, 37–41 weeks; post-term, >41 weeks), infant sex (female, male), BW (low, <2,500 g; normal, 2,500-3,500 g; high, >3,500 g), maternal smoking during pregnancy (yes, no), maternal age (<20, 20–29, 30–39, ≥40 years), season of birth (spring, March–May; summer, June–August; autumn, September–November; winter, December–February), and maternal country of birth (UK, non-UK). Mother’s occupation variable was derived from the SMR02 and classified according to the National Statistics Socio-economic Classification (NS-SEC), which categorizes individuals into broader socio-economic groups based on their occupation. For our study, we combined the original eight NS-SEC occupation categories into five broader groups as a surrogate for socio-economic status (high-skilled, intermediate-skilled, low-skilled, never worked/unemployed, unclassifiable). Students, occupations not stated or inadequately described, or not classifiable for other reasons, were categorised in the ‘unclassifiable’ group. The detailed description of variables is provided in Table S1.

### 2.5 Statistical Analysis

We described the distribution of all study variables, including exposure and outcome variables, among children in the cohort. We assessed the proportion of infants living in areas where annual PM_2_._5_ concentrations exceeded the 2021 WHO annual air quality guideline (AQG) threshold of 5 μg/m³. We calculated antibiotics dispensing rates per 1,000 child-years, both overall and stratified by sample characteristics.

In regression models, the association between dispensed course of antibiotics during the first year of life and prenatal PM_2_._5_ exposure was quantified per interquartile range (IQR) increase in concentration (μg/m³). We also evaluated effects per 1 and 5 μg/m³ increases in concentration. We fitted logistic regression models to estimate odds ratios (ORs) and 95% confidence intervals (CIs). Multicollinearity across covariates was checked using as a threshold a variance inflation factor of 2.5 and a tolerance of 0.5. We fitted negative binomial regression models to estimate incidence rate ratios (IRRs) and 95% CIs for the association between prenatal PM_2.5_ exposure and the rate of dispensed amoxicillin and phenoxymethylpenicillin courses during infancy. Owing to overdispersion in the rates, negative binomial regression was preferred to Poisson regression. We developed directed acyclic graphs (DAGs) to identify the minimum set of variables necessary to account for confounding (Figure S1). Based on this, we adjusted for year of birth, season of birth, mother’s country of birth, and mother’s occupation, as these variables were deemed sufficient for estimating the total effect of PM_2.5_. In the logistic regression models, we accounted for potential bias due to differential follow-up time by restricting the analysis to children who contributed a full year of follow-up; we therefore excluded children who died or migrated out of Scotland before their first birthday. For the negative binomial regression models, we allowed for varying lengths of follow-up time in years by including the individual follow-up as an offset variable.

All statistical analyses were conducted using Stata version 16.1.

## 3. Results

### 3.1 Cohort

The birth cohort initially included 541,227 births occurring between January 2009 and December 2018 with a valid NRS record that were linked with PIS dataset (Figure 1). Following linkage to air pollution data, 537,813 births were matched. Subsequent exclusions were applied to infants who did not meet a minimum follow-up requirement of 1 day (n=199); moreover, extreme values were excluded: BW <500 g (n=143), and those born at <24 weeks of gestation (n=154), resulting in the exclusion of 240 infants. We excluded observations with missing data for weighted air pollution exposure during pregnancy variable (n=12,604; due to missing gestational age and/or air pollution data, because their exposure variable could not be derived), maternal occupation (n=8), and maternal country of origin (n=58), corresponding to an additional 12,664 exclusions. The final analytical cohort comprised 524,710 births.

**Figure 1.**
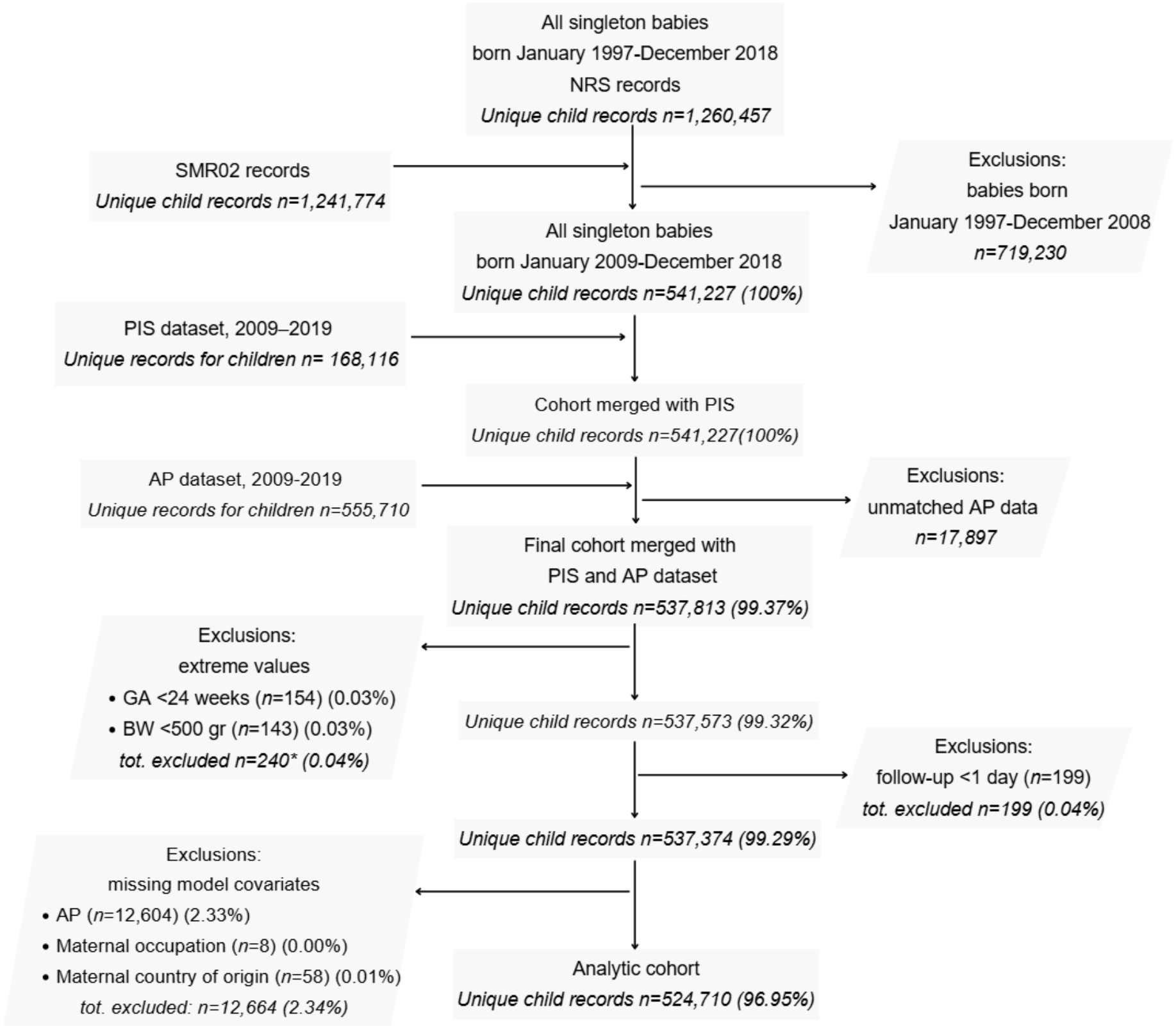
Flow diagram of linkages and exclusions to develop the study cohort, Scotland, 2009-2018. *Numbers do not sum to 240 because some children had extreme values for both variables **Numbers do not sum to 12,664 because some children had missing data for multiple variables Abbreviations: NRS, National Records of Scotland; SMR02, Scottish Morbidity Record 02; PIS, PIS: Prescribing Information System; AP: air pollution; GA: gestational age; BW: birth weight.

### 3.2 Descriptive characteristics

Descriptive statistics for all study variables, together with amoxicillin and phenoxymethylpenicillin dispensing rates per 1,000 child-years across strata of sample characteristics, are presented in Table 1, Table S2. The outcomes distribution is reported in Table 2, while descriptive statistics for exposure measures in Table 3.

**Table 1.**
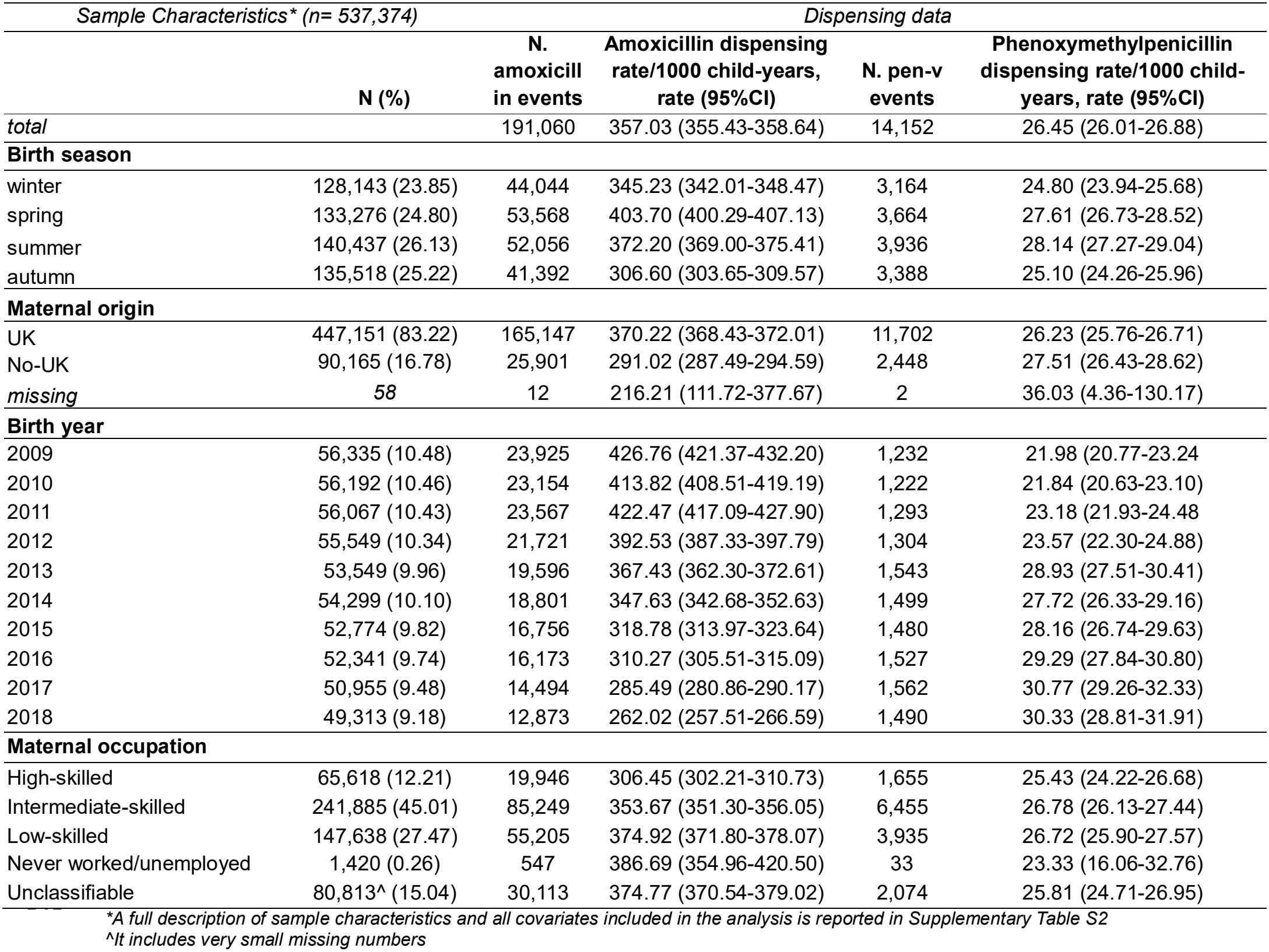
Distribution of study variables and antibiotic dispensing rates, Scotland, 2009-2018.

**Table 2.**
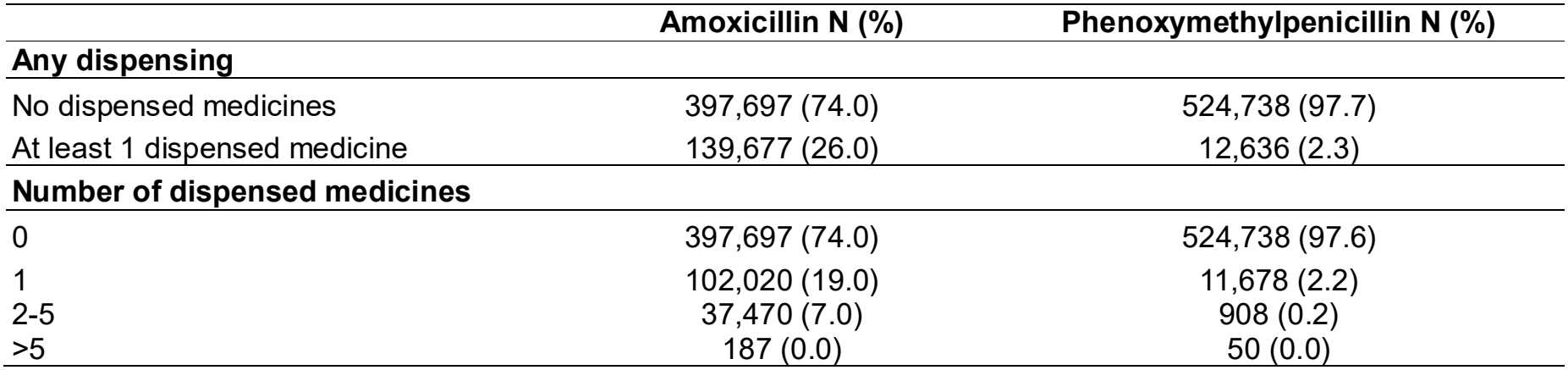
Distribution of antibiotic dispensing during the first year of life (n= 537,374), Scotland, 2009-2018.

|  | **Amoxicillin N (%)** | **Phenoxymethylpenicillin N (%)** |
|---|---|---|
| **Any dispensing** |  |  |
| No dispensed medicines | 397,697 (74.0) | 524,738 (97.7) |
| At least 1 dispensed medicine | 139,677 (26.0) | 12,636 (2.3) |
| **Number of dispensed medicines** |  |  |
| 0 | 397,697 (74.0) | 524,738 (97.6) |
| 1 | 102,020 (19.0) | 11,678 (2.2) |
| 2-5 | 37,470 (7.0) | 908 (0.2) |
| >5 | 187 (0.0) | 50 (0.0) |

**Table 3.** Distribution of prenatal exposure PM2.5 (n= 537,374), Scotland, 2009-2018.

| **Measure** |  |
|---|---|
| Mean (±SD), µg/m<sup>3</sup> | 7.15 (±1.37) |
| Minimum, µg/m<sup>3</sup> | 2.85 |
| 1<sup>st</sup> quartile | 6.14 |
| 2<sup>nd</sup> quartile | 7.08 |
| 3<sup>rd</sup> quartile | 8.10 |
| Maximum, µg/m<sup>3</sup> | 16.52 |
| IQR, µg/m<sup>3</sup> | 1.96 |

*\*missing data: n = 12,604.*

Maternal mean age was 29.4 years and the majority were UK-born (83.2%) and employed in intermediate-skilled occupations (45.0%) and did not smoke during pregnancy (82.0%). Most infants were born at term (71.9%) and in the normal BW category (81.8%). Births were relatively evenly distributed across seasons, with a slightly higher proportion occurring in summer (26.1%). By one year of age, 0.8% of infants had transferred out of Scotland and 0.2% had died (Table 1, Table S2).

The overall amoxicillin dispensing rate was 357.03 per 1,000 child-years (95% CI: 355.43-358.64) and generally decreased across the study years from 2009-2018, while the phenoxymethylpenicillin dispensing rate was 26.45 per 1,000 child-years (95% CI: 26.01-26.88) and increased over time. The crude dispensing rates for both antibiotics varied across maternal and infant characteristics (Table 1, Table S2). For instance, amoxicillin rate was higher among infants born to mothers of UK origin than among those born to mothers of non-UK origin (370.2 [95% CI: 368.43-372.01] vs 291.0 [95% CI: 287.49-294.59]), and across maternal occupational categories it ranged from 386.7 (95% CI: 354.96-420.50) for never worked/unemployed to 306.5 (95% CI: 302.21-310.73) for high-skilled per 1,000 child-years. Overall, 26.0% of children had at least one dispensed course of amoxicillin during the first year of life, compared with 2.3% who had at least one dispensed course of phenoxymethylpenicillin (Table 2).

The mean ± SD time-weighted pregnancy average PM_2.5_ concentration was 7.15 µg/m³ ± 1.37V(Table 3). Overall, 95.9% of children were exposed to average prenatal PM_2.5_ concentrations exceeding the WHO annual AQG value of 5 µg/m³ (Table S2). The distribution of exposure across all strata is also reported in Table S3.

### 3.2 Association between air pollution and dispensed antibiotics

#### Amoxicillin dispensing

In adjusted analysis, an IQR increase in prenatal PM_2.5_ exposure (1.96 µg/m³) was associated with 13% higher odds of at least one dispensed amoxicillin (aOR 1.13; 95% CI: 1.12-1.14) (Figure 2). An IQR increase in prenatal PM_2.5_ exposure was associated with an 11% higher rate of amoxicillin dispensing (aIRRs: 1.11; 95% CI: 1.10-1.12) (Figure 3).

**Figure 2.**
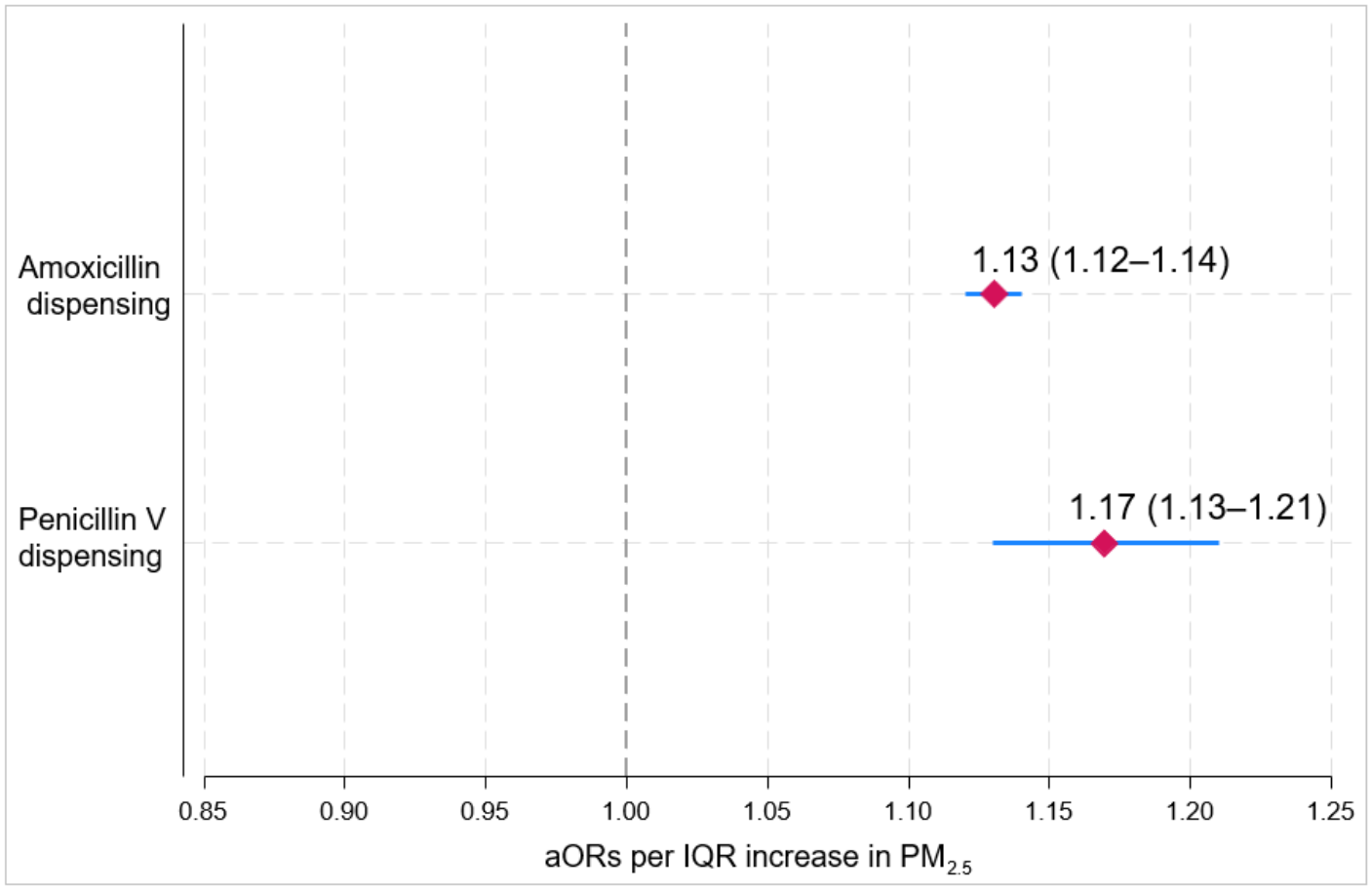
Adjusted Odds Ratios for the Association Between Prenatal PM_2_._5_ Exposure and Antibiotic Dispensing. Adjusted Odds ratios (ORs) and 95% confidence intervals (CIs) for the association between an interquartile range (IQR) increase in PM2.5 concentrations and the odds of amoxicillin/phenoxymethylpenicillin dispensing among children in Scotland born between January 2009 and December 2018 (n=519,666). ORs were estimated from logistic regression models adjusted for season of birth, year of birth, mother’s country of birth, and mother’s occupation. After excluding children who died or migrated out of Scotland before age 1, the final cohort included 519,666 children.

**Figure 3.**
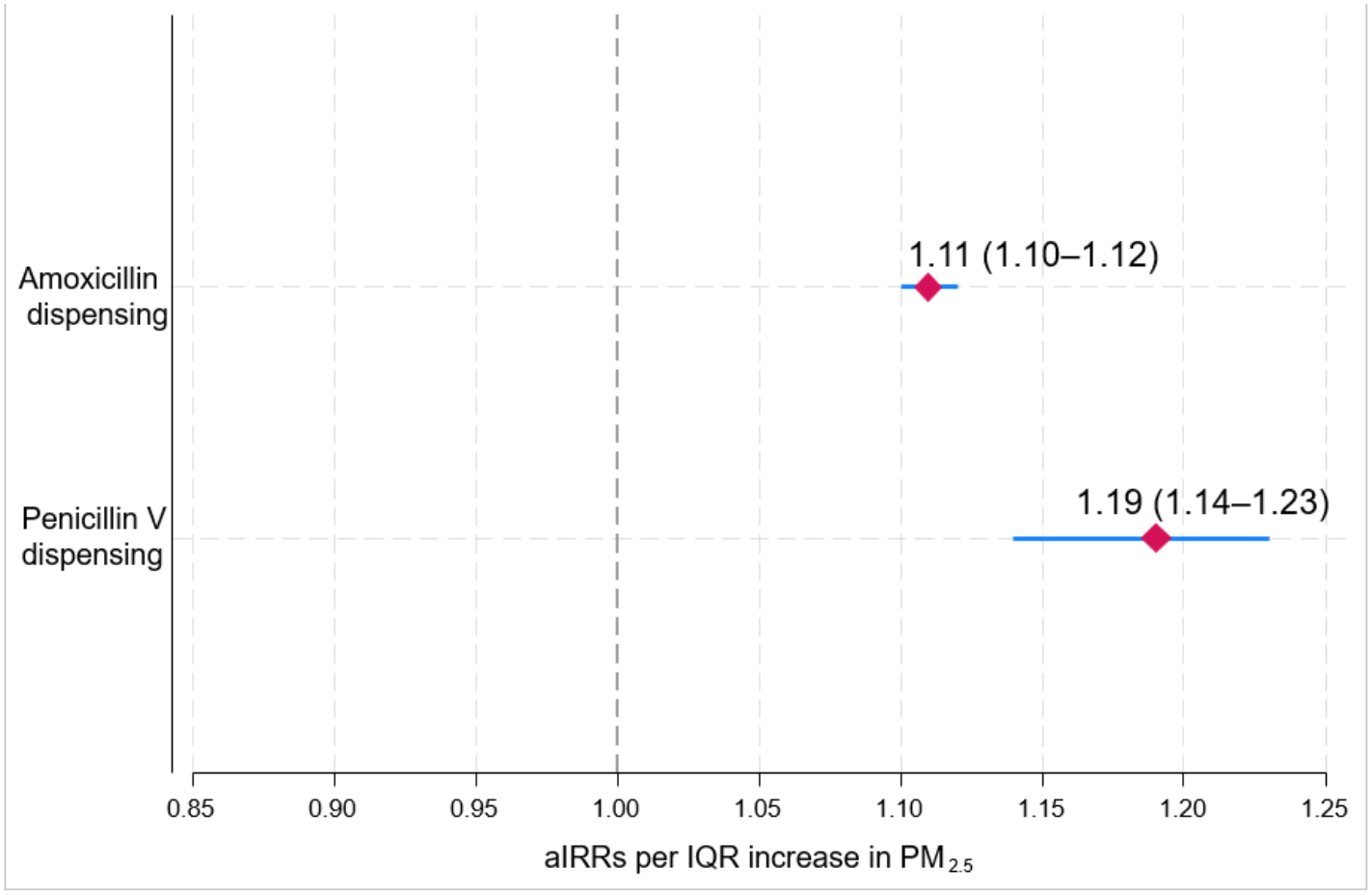
Adjusted Incidence Rate Ratios for the Association Between Prenatal PM_2_._5_ Exposure and Antibiotic Dispensing. Adjusted Incidence rate ratios (aIRRs) and 95% confidence intervals (CIs) for the association between an interquartile range (IQR) increase in PM2.5 concentrations and amoxicillin/phenoxymethylpenicillin dispensing rates among children in Scotland born between January 2009 and December 2018 (n=524,710). IRRs were estimated from negative binomial regression models adjusted for season of birth, year of birth, mother’s country of birth, and mother’s occupation.

#### Phenoxymethylpenicillin dispensing

In adjusted analyses, an IQR increase (1.96 µg/m³) in prenatal PM_2.5_ exposure was associated with 17% odds of at least one dispensed phenoxymethylpenicillin during the first year of life (aOR 1.17; 95% CI: 1.13-1.21) (Figure 2) and an 19% higher rate of phenoxymethylpenicillin dispensing (aIRRs: 1.19; 95% CI: 1.14-1.23) during infancy (Figure 3).

Detailed effect estimates per 1-unit and 5-unit increases, are presented in Tables S4-S7.

## 4. Discussion

In a Scottish cohort where the vast majority of infants were exposed to annual PM2.5 levels above the WHO AQG threshold of 5 µg/m³, we found that a 1-IQR increase in prenatal PM2.5 exposure was associated with higher odds of receiving at least one dose of amoxicillin and phenoxymethylpenicillin during infancy – two antibiotics commonly prescribed for RTIs. Higher PM_2.5_ exposure was also associated with higher rates of antibiotic dispensation.

This is the largest population-based study to date to examine the association between prenatal exposure to ambient PM_2.5_ and community dispensed antibiotics during infancy. Among few investigations using community-dispensed medications to ascertain outcomes, this study extends research largely relying on LRTI-related hospital admissions or, more commonly, parent-reported respiratory outcomes (31). Our analysis used linked national birth, maternity, mortality and community antibiotic dispensing records from Scotland, which has a long-standing national data linkage infrastructure. The use of routinely collected national data minimized recall bias and enabled near-complete follow-up within a well-defined population. Our approach also enabled adjustment for important maternal confounders indicating socio-economic status at individual level, including maternal age and occupation. The large and socioeconomically diverse cohort enhanced statistical power and may enhance the generalizability of our findings to similar high-income settings. Exposure to PM_2.5_ was estimated using high-resolution modelled data, allowing for detailed spatial assessment of ambient concentrations during pregnancy.

We recognize several limitations. First, using prenatal PM2.5 exposure based on maternal residential address at delivery may have introduced exposure misclassification. Our exposure estimates also do not reflect personal exposures and we did not have information on time-activity patterns (47). Future studies should account for residential mobility and indoor air pollution; moreover, temporally resolved assessments, including trimester-specific and early postnatal PM_2_._5_ estimates and other relevant pollutants. Second, dispensing data covered only prescriptions issued and dispensed in community settings, capturing less severe infections managed in primary care. The PIS dispensing data do not include information on indications, and although key indications for amoxicillin and phenoxymethylpenicillin are RTIs, they may also be described for other suspected infections. However, antibiotics are still frequently prescribed for respiratory infections when the causative pathogen is unknown (48). Finally, restricting to live-born children who survived until their first birthday in the logistic regression models may have introduced live birth bias, since prenatal PM2.5 exposure may result in early pregnancy losses or premature mortality had they survived. The direction and magnitude of this potential bias remain uncertain; although we allowed for loss to follow-up due to infant mortality in the rate regression models, we could not take stillbirths or pregnancy losses into account due to lack of data on these outcomes.

No previous large population-based studies have examined the association between prenatal PM_2.5_ exposure and community dispensing of amoxicillin and phenoxymethylpenicillin during infancy. Evidence directly addressing this association is limited. In a smaller cohort from Bradford, PM_2_._5_ exposure was not significantly associated with amoxicillin prescribing during the first year of life, leading to call for larger population-based studies covering broader geographical areas and greater exposure variability, a gap the present study was designed to address (32). More broadly, relatively few studies have investigated antibiotic use in relation to air pollution exposure during pregnancy or early childhood, and much of the available evidence comes from distinct exposure settings, including wildfires and coal-mine fires. These studies differ substantially in their analytical populations, exposure assessment, definition, and outcome evaluation, limiting direct comparisons, and the available findings remain heterogeneous. A recent population-based case-control study specifically examined respiratory infections associated with amoxicillin dispensing and reported significant positive associations with prenatal PM_2_._5_ exposure during specific developmental windows, focusing on severe wildfire seasons (49). Ziou et al. examined both mine fire-related and background PM_2_._5_ in relation to primary care utilization, reporting higher antibiotic dispensing following exposure to background PM_2_._5_ during infancy, but not following prenatal exposure (50). Shao et al., also focusing on coal mine fire-related PM_2_._5_, observed significant increased antibiotic dispensing for infants following postnatal, but not in utero, exposure (51). Finally, evidence from the general population further supports the plausibility of an association between background air pollution and antimicrobial use: a study among individuals aged ≥12 years found that a 10 μg/m³ increase in PM_2_._5_ was associated with antimicrobial consumption in primary care consultations for acute respiratory symptoms (52).

Our findings are also broadly consistent with previous studies reporting associations between air pollution exposure and increased respiratory morbidity in early childhood, although relatively few studies have examined prenatal exposure specifically. Postnatal exposure to fine particulate matter has been associated with a higher risk of respiratory infections (30,53), greater primary care utilization (54), and hospital admissions among children (55,56). For instance, Nhung et al. found that each 10 μg/m³ increase in short-term PM_2_._5_ exposure was associated with a 1.8% increase in pneumonia-related hospitalizations among children (56). Our findings extend this literature by examining antibiotic dispensing; focusing on that rather than hospital admissions (31), this study provides complementary evidence on the potential downstream healthcare implications of prenatal air pollution exposure.

The proportion of infants receiving at least one amoxicillin dispensing in our study (26%) was lower than in Bradford cohort, UK (32), where 42.5% of children were prescribed amoxicillin during their first year of life. However, prescribing data typically yield higher rates than dispensing data and may include unfilled prescriptions. Differences in population characteristics and clinical practice may also contribute to variation between settings. We also observed higher antibiotic dispensing rates among children born in spring and summer, consistent with findings from the Bradford cohort (32). Socioeconomic circumstances have also been associated with variation in paediatric antibiotic use. A Danish study (57) reported lower rates of antibiotic prescribing among children from higher socioeconomic backgrounds, a pattern consistent with the socioeconomic gradient observed in our cohort. Emerging evidence further suggests broader links between air pollution and antimicrobial resistance (58). A recent global analysis reported consistent correlations between PM_2_._5_ concentrations and antibiotic resistance patterns (58). Although we did not assess resistance directly, the observed association between exposure and increased antibiotic is compatible with growing evidence that air pollution may influence infection susceptibility and antibiotic use.

Widespread prenatal exposure to PM_2.5_ above international targets underscores a structural, population-level challenge shaped by transport, urban planning, housing, industry, and environmental regulation. Reducing exposure requires cross-sector action beyond individual behavioral changes. Clean air zones and low-emission transport policies demonstrate that traffic-related pollution can be reduced. In Bradford, a clean air zone was associated with reductions in nitrogen dioxide concentrations and fewer emergency and primary care visits for respiratory conditions (59). The London Ultra Low Emission Zone also appeared to improve school-age children’s lung growth trajectories. Although causal pathways remain complex and context-specific (60), these findings suggest that environmental regulation can translate into tangible respiratory health benefits. Reducing ambient particulate matter may therefore reduce early-life infection burden and associated antibiotic use and may potentially contribute to lowering the risk of antimicrobial resistance.

In conclusion, higher prenatal exposure to PM_2_._5_ was associated with increased odds and greater frequency of amoxicillin and phenoxymethylpenicillin dispensing during the first year of life. These findings suggest that ambient particulate air pollution may contribute to early-life infection burden and subsequent antibiotic use. Future research should use trimester- or month-specific exposure estimates to identify critical windows during pregnancy and infancy, examine developmental and mediating pathways involving foetal growth, birth outcomes, and early immune or lung development, and better address residual socioeconomic confounding linked to baseline health, housing conditions, and other determinants of infection risk. Sustained efforts to reduce ambient air pollution, however, remain central to public health.

## Transparency Declarations Author Contributions Statement

Conceptualization: PH, SA, BDS; Data curation and formal analysis MR, SA; Funding acquisition: PH, BDS, SC; Methodology: MR, SA, AR, PH, BDS; Writing-original draft: SA and MR; Writing-review and editing: PH, AR, SA, MR, BDS, SC

## Data Availability Statement

The data used for this study are not openly available and cannot be reshared by the authors. Data access can be requested from the Electronic Data Research and Innovation Service (eDRIS) team at Public Health Scotland. Please see here: https://publichealthscotland.scot/resources-and-tools/health-intelligence-and-data-management/electronic-data-research-and-innovation-service-edris/overview/what-is-edris/ for contact details and application procedure.

## Acknowledgements

We acknowledge the support of the Electronic Data Research and Innovation Service (eDRIS) team at Public Health Scotland and the Data Access Team at National Records for Scotland without whom this study would not have been possible. We are particularly grateful to Hannah Mackenzie and Diane Rennie. This work uses data provided by patients and collected by the NHS as part of their care and support.

## Ethical considerations

This study was approved by the NHS Scotland Public Benefit and Privacy Panel for Health and Social Care (HSC-PBPP) and the Statistics Public Benefit and Privacy Panel, reference 1819-0049, and the University of Edinburgh School of Geosciences Ethics Committee, reference 2020-401.

## Clinical Trial Registration Statement

Clinical trial number: not applicable

