## Supplementary material for "Prenatal Exposure to Ambient Fine Particulate Matter and Antibiotic Dispensing for Infant Respiratory Infections: A National Birth Cohort Study"

**Supplementary Materials**

**Figure S1: Directed Acyclic Graph (DAG) of the Hypothesized Causal Relationship Between Prenatal PM_2.5_ Exposure and Dispensing of Amoxicillin and Phenoxymethylpenicillin in Infancy.**

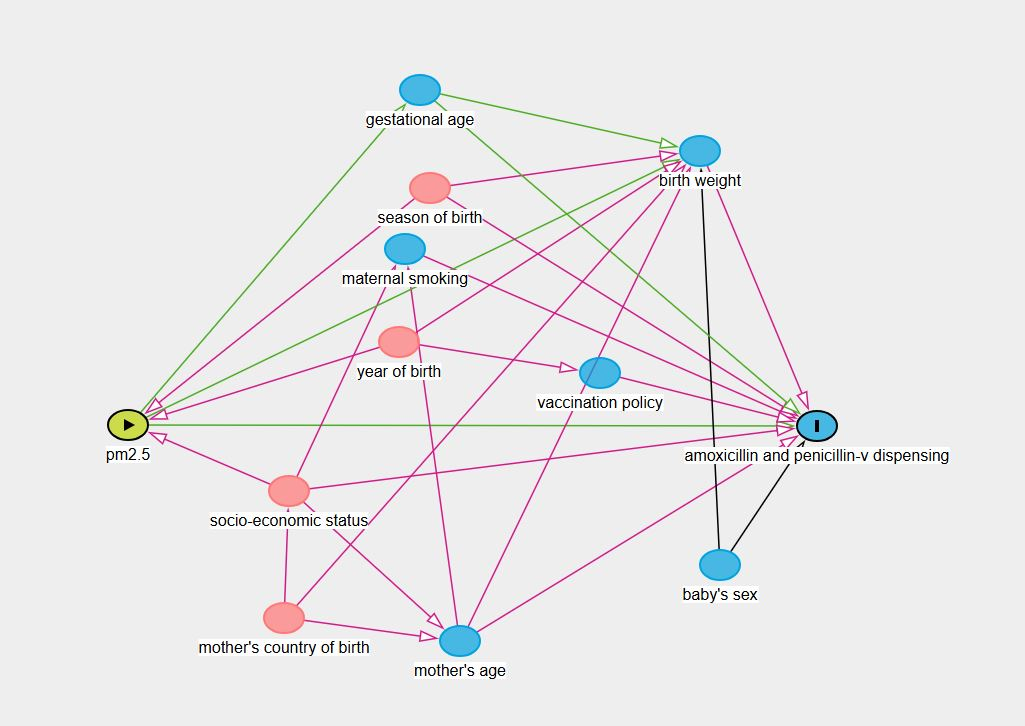

*Green node represents the exposure (prenatal PM_2.5_). The outcome, dispensing of amoxicillin and phenoxymethylpenicillin, is shown as a blue node marked with a vertical bar (“|”). Red nodes indicate confounders, and light blue nodes denote other covariates. Arrows represent assumed causal directions based on prior knowledge.*

**Table S1: Included Variables and Their Descriptions**

| **Variables** | **Source** | **Type** | **Coding** |
| --- | --- | --- | --- |
| PM_2.5_ exposure | DEFRA | continuous | 1-unit increase; 5-unit increase; IQR increase |
| Amoxicillin | PIS | count and binary | binary: 0 = not dispensed, 1 = dispensed; Count: 1, 2, 3, etc. |
| Phenoxymethylpenicillin | PIS | count and binary | binary: 0 = not dispensed, 1 = dispensed; Count: 1, 2, 3, etc. |
| Maternal age | SMR-02 | Categorical | <20, 20-29, 30-39, ≥40 yrs |
| Maternal smoking | SMR-02 | binary | smoked = yes during pregnancy, did not smoke = no during pregnancy |
| Year of birth | NRS | categorical | e.g., 2000, 2001, etc. |
| Baby’s sex | NRS | categorical | male, female |
| Birth season | Derived from NRS | categorical | autumn (September-November), winter (December-February), spring (March-May), summer (June-August) |
| Birthweight | SMR-02 | continuous | Measured in grams (e.g., 3200g, 2800g, etc.) |
| ‍Gestational age | SMR-02 | continuous | Measured in weeks (e.g., 37, 40, etc.) |
| ‍Mother’s country of birth | NRS | binary | UK, Non-UK |
| ‍Mother’s occupation | NRS | categorical | High, moderate, low, unemployed, NA |

**Table S2: Antibiotic dispensing rates across strata of study variables in Scotland, 2009-2018**

| *Sample Characteristics (n= 537,374)* | | *Dispensing data* | | | | |
| --- | --- | --- | --- | --- | --- | --- |
|  | **N (%)** | **N. amoxicillin events** | **Amoxicillin dispensing rate/1000 child-years,**  **rate (95%CI)** | **N. pen-v events** | **Phenoxymethylpenicillin dispensing rate/1000 child-years, rate (95%CI)** | |
| *Total* |  | 191,060 | 357.03 (355.43-358.64) | 14,152 | 26.45 (26.01-26.88) | |
| **Maternal age, years**  Mean (SD) | 29,39 (5.85) |  |  |  |  | |
| **Maternal age group** |  |  |  |  |  | |
| <20 years | 26,012 (4.94) | 9,038 | 348.77 (341.6-356.03) | 626 | 24.16 (22.30-26.13) | |
| 20-29 years | 234,907 (44.64) | 88,278 | 377.31 (374.83-379.81) | 6,501 | 27.79 (27.11-28.47) | |
| 30-39 years | 245,662 (46.68) | 84,469 | 345.27 (342.95-347.61) | 6,357 | 25.98 (25.35-26.63) | |
| ≥ 40 years | 19,661 (3.74) | 5,798 | 296.09 (288.52-303.82) | 426 | 21.76 (9.74-23.92) | |
| *missing* | *11,132* | 3,477 | 315.17 (304.78-325.82) | 242 | 21.94 (19.26-24.88) | |
| **Infant sex** |  |  |  |  |  | |
| male | 276,003 (51.36) | 109,644 | 398.98 (396.62-401.35) | 8,123 | 29.56 (28.92-30.21) | |
| female | 261,371 (48.64) | 81,416 | 312.75 (310.60-314.90) | 6,029 | 23.16 (22.58-23.75) | |
| **Birth season** |  |  |  |  |  | |
| winter | 128,143 (23.85) | 44,044 | 345.23 (342.01-348.47) | 3,164 | 24.80 (23.94-25.68) | |
| spring | 133,276 (24.80) | 53,568 | 403.70 (400.29-407.13) | 3,664 | 27.61 (26.73-28.52) | |
| summer | 140,437 (26.13) | 52,056 | 372.20 (369.00-375.41) | 3,936 | 28.14 (27.27-29.04) | |
| autumn | 135,518 (25.22) | 41,392 | 306.60 (303.65-309.57) | 3,388 | 25.10 (24.26-25.96) | |
| **Maternal origin** |  |  |  |  | |  |
| UK | 447,151 (83.22) | 165,147 | 370.22 (368.43-372.01) | 11,702 | | 26.23 (25.76-26.71) |
| No-UK | 90,165 (16.78) | 25,901 | 291.02 (287.49-294.59) | 2,448 | | 27.51 (26.43-28.62) |
| *missing* | *58* | 12 | 216.21 (111.72-377.67) | 2 | | 36.03 (4.36-130.17) |
| **Smoking in pregnancy** |  |  |  |  | |  |
| No | 409,935 (81.88) | 35,805 | 396.04 (391.95-400.16) | 2,189 | | 24.21 (23.21-25.25) |
| Yes | 90,692 (18.12) | 142,041 | 347.95 (346.14-349.76) | 10,972 | | 26.88 (26.38-27.38) |
| *missing* | *36,747* | 13,214 | 362.01 (355.86-368.23) | 991 | | 27.15 (25.49-28.89) |
| **Birthweight, gr**  Mean (SD) | 3,419.78 (565.00) |  |  |  | |  |
| **Birthweight group** |  |  |  |  | |  |
| Low | 26,758 (5.09) | 9,319 | 352.60 (345.48-359.83) | 691 | | 26.15 (24.23-28.17) |
| Normal | 429,631 (81.79) | 152,023 | 355.17 (353.39-356.96) | 11,247 | | 26.28 (25.79-26.77) |
| High | 68,906 (13.12) | 25,926 | 377.38 (372.80-382.00) | 1,944 | | 28.30 (27.05-29.58) |
| *missing* | *12,079* | 3792 | 316.60 (306.60-326.84) | 270 | | 22.54 (19.93-25.40) |
| **Gestational age, weeks**  Mean (SD) | 39.22 (1.83) |  |  |  | |  |
| **Gestational age category** |  |  |  |  | |  |
| Pre-term | 31,088 (5.92) | 11,837 | 384.81 (377.90-391.80) | 894 | | 29.06 (27.19-31.03) |
| Term | 377,322 (71.89) | 137,263 | 365.16 (363.23-367.10) | 10,154 | | 27.01 (26.49-27.54) |
| Post-term | 116,485 (22.19) | 38,043 | 327.66 (324.37-330.97) | 2,800 | | 24.12 (23.23-25.03) |
| *missing* | *12,479* | 3,917 | 316.54 (306.70-326.61) | 304 | | 24.57 (21.88-27.49) |
| **Birth year** |  |  |  |  | |  |
| 2009 | 56,335 (10.48) | 23,925 | 426.76 (421.37-432.20) | 1,232 | | 21.98 (20.77-23.24 |
| 2010 | 56,192 (10.46) | 23,154 | 413.82 (408.51-419.19) | 1,222 | | 21.84 (20.63-23.10) |
| 2011 | 56,067 (10.43) | 23,567 | 422.47 (417.09-427.90) | 1,293 | | 23.18 (21.93-24.48 |
| 2012 | 55,549 (10.34) | 21,721 | 392.53 (387.33-397.79) | 1,304 | | 23.57 (22.30-24.88) |
| 2013 | 53,549 (9.96) | 19,596 | 367.43 (362.30-372.61) | 1,543 | | 28.93 (27.51-30.41) |
| 2014 | 54,299 (10.10) | 18,801 | 347.63 (342.68-352.63) | 1,499 | | 27.72 (26.33-29.16) |
| 2015 | 52,774 (9.82) | 16,756 | 318.78 (313.97-323.64) | 1,480 | | 28.16 (26.74-29.63) |
| 2016 | 52,341 (9.74) | 16,173 | 310.27 (305.51-315.09) | 1,527 | | 29.29 (27.84-30.80) |
| 2017 | 50,955 (9.48) | 14,494 | 285.49 (280.86-290.17) | 1,562 | | 30.77 (29.26-32.33) |
| 2018 | 49,313 (9.18) | 12,873 | 262.02 (257.51-266.59) | 1,490 | | 30.33 (28.81-31.91) |
| **Maternal occupation** |  |  |  |  | |  |
| High-skilled | 65,618 (12.21) | 19,946 | 306.45 (302.21-310.73) | 1,655 | | 25.43 (24.22-26.68) |
| Intermediate-skilled | 241,885 (45.01) | 85,249 | 353.67 (351.30-356.05) | 6,455 | | 26.78 (26.13-27.44) |
| Low-skilled | 147,638 (27.47) | 55,205 | 374.92 (371.80-378.07) | 3,935 | | 26.72 (25.90-27.57) |
| Never worked/unemployed | 1,420 (0.26) | 547 | 386.69 (354.96-420.50) | 33 | | 23.33 (16.06-32.76) |
| Unclassifiable | 80,813* (15.04) | 30,113 | 374.77 (370.54-379.02) | 2,074 | | 25.81 (24.71-26.95) |
| **Weighted PM_2.5_ in pregnancy** |  |  |  |  | |  |
| ≤ 5 µg/m³ | 21,749 (4.14) | 4,896 | 226.10 (219.81-232.52) | 388 | | 17.92 (16.18-19.79) |
| >5 µg/m³ | 503,021 (95.86) | 182,218 | 363.72 (362.05-365.39) | 13,455 | | 26.86 (26.41-27.31) |
| *missing* | *12,604* | 3,946 | 315.77 (305.99-325.78) | 309 | | 24.73 (22.05-27.64) |
| **Transfer before age 1** |  |  |  |  | |  |
| yes | 4,427 (0.82) |  |  |  | |  |
| no | 536,947 (99.18) |  |  |  | |  |
| **Death before age 1** |  |  |  |  | |  |
| yes | 819 (0.15) |  |  |  | |  |
| no | 536,555 (99.85) |  |  |  | |  |

**it includes very small missing numbers*

**Table S3: Mean PM_2.5_ concentrations according to the cohort characteristics**

| **Variables** | **Observations (n)** | | **Mean (±SD) PM_2.5_** | |
| --- | --- | --- | --- | --- |
| **Maternal age** | |  | |  |
| <20 years | | 25,923 | | 7.26 (1.32) |
| 20-29 years | | 234,254 | | 7.17 (1.36) |
| 30-39 years | | 244,982 | | 7.13 (1.38) |
| ≥40 years | | 19,611 | | 7.09 (1.39) |
| **Baby’s sex** | |  | |  |
| Male | | 269,665 | | 7.15 (1.37) |
| Female | | 255,105 | | 7.16 (1.37) |
| **Birth season** | |  | |  |
| Autumn | | 125,207 | | 7.17 (1.39) |
| Spring | | 130,039 | | 7.16 (1.33) |
| Summer | | 137,147 | | 7.14 (1.35) |
| Winter | | 132,377 | | 7.15 (1.40) |
| **Birth year** | |  | |  |
| 2009 | | 54,729 | | 6.73 (1.14) |
| 2010 | | 54,631 | | 7.94 (1.32) |
| 2011 | | 54,427 | | 8.27 (1.18) |
| 2012 | | 54,110 | | 7.88 (1.06) |
| 2013 | | 52,594 | | 7.86 (1.01) |
| 2014 | | 53,223 | | 7.93 (1.06) |
| 2015 | | 51,605 | | 6.84 (1.08) |
| 2016 | | 51,070 | | 5.99 (0.72) |
| 2017 | | 49,899 | | 5.92 (0.74) |
| 2018 | | 48,482 | | 5.90 (0.78) |
| **Gestational age** | |  | |  |
| Pre-term | | 31,083 | | 7.09 (1.36) |
| Term | | 377,245 | | 7.13 (1.37) |
| Post-term | | 116,442 | | 7.25 (1.36) |
| **Occupation** | |  | |  |
| High | | 63,596 | | 7.27 (1.39) |
| Middle | | 236,180 | | 7.09 (1.37) |
| Low | | 144,688 | | 7.10 (1.36) |
| Un-employed | | 1,388 | | 7.18 (1.31) |
| Unclassiable | | 78,910 | | 7.34 (1.36) |
| **Mother origin** | |  | |  |
| UK | | 436,975 | | 7.09 (1.33) |
| no-UK | | 87,743 | | 7.46 (1.49) |
| **Smoking pregnancy** | |  | |  |
| Yes | | 408,870 | | 7.14 (1.37) |
| No | | 90,416 | | 7.10 (1.33) |
| **Amoxicillin dispensation** | |  | |  |
| No medicines | | 388,008 | | 7.11 (1.38) |
| At least one | | 136,762 | | 7.28 (1.33) |
| **Penicillin dispensation** | |  | |  |
| No medicines | | 512,402 | | 7.15 (1.37) |
| At least one | | 12,368 | | 7.15 (1.32) |

**Table S4: Logistic Regression Models Results for Amoxicillin Dispensing**

|  | **aOR ^a^** | **95% CI** | **aOR ^b^** | **95% CI** | **aOR ^c^** | **95% CI** |
| --- | --- | --- | --- | --- | --- | --- |
| **PM_2.5_ exposure** | 1.13 | 1.12-1.14 | 1.06 | 1.06-1.07 | 1.37 | 1.32-1.41 |
| **Year of birth** |  |  |  |  |  |  |
| 2009 | ref |  |  |  |  |  |
| 2010 | 0.90 | 0.88-0.93 | 0.90 | 0.88-0.93 | 0.90 | 0.88-0.93 |
| 2011 | 0.90 | 0.88-0.93 | 0.90 | 0.88-0.93 | 0.90 | 0.88-0.93 |
| 2012 | 0.84 | 0.82-0.87 | 0.84 | 0.82-0.87 | 0.84 | 0.82-0.87 |
| 2013 | 0.78 | 0.76-0.80 | 0.78 | 0.76-0.80 | 0.78 | 0.76-0.80 |
| 2014 | 0.73 | 0.71-0.75 | 0.73 | 0.71-0.75 | 0.73 | 0.71-0.75 |
| 2015 | 0.70 | 0.68-0.72 | 0.70 | 0.68-0.72 | 0.70 | 0.68-0.72 |
| 2016 | 0.72 | 0.70-0.74 | 0.72 | 0.70-0.74 | 0.72 | 0.70-0.74 |
| 2017 | 0.65 | 0.63-0.67 | 0.65 | 0.63-0.67 | 0.65 | 0.63-0.67 |
| 2018 | 0.61 | 0.60-0.63 | 0.61 | 0.60-0.63 | 0.61 | 0.60-0.63 |
| **Season birth** |  |  |  |  |  |  |
| Autumn | ref |  |  |  |  |  |
| Winter | 1.17 | 1.15-1.19 | 1.17 | 1.15-1.19 | 1.17 | 1.15-1.19 |
| Spring | 1.41 | 1.38-1.43 | 1.41 | 1.38-1.43 | 1.41 | 1.38-1.43 |
| Summer | 1.25 | 1.23-1.27 | 1.25 | 1.23-1.27 | 1.25 | 1.23-1.27 |
| **Occupation** |  |  |  |  |  |  |
| High | ref |  |  |  |  |  |
| Middle | 1.16 | 1.14-1.18 | 1.16 | 1.14-1.18 | 1.16 | 1.14-1.18 |
| Low | 1.21 | 1.19-1.24 | 1.21 | 1.19-1.24 | 1.21 | 1.19-1.24 |
| Unemployed | 1.24 | 1.10-1.40 | 1.24 | 1.10-1.40 | 1.24 | 1.10-1.40 |
| NA | 1.18 | 1.16-1.21 | 1.18 | 1.15-1.21 | 1.18 | 1.16-1.21 |
| **Mother origin country** |  |  |  |  |  |  |
| UK | ref |  |  |  |  |  |
| No-UK | 0.76 | 0.75-0.78 | 0.76 | 0.75-0.78 | 0.76 | 0.75-0.78 |

*^a^ Effect estimate expressed per interquartile range (IQR) increase
^b^ Effect estimate expressed per 1-unit increase
^c^ Effect estimate expressed per 5-unit increase*

**Table S5: Logistic Regression Models Results for Phenoxymethylpenicillin Dispensing**

|  | **aOR ^a^** | **95% CI** | **aOR ^b^** | **95% CI** | **aOR ^c^** | **95% CI** |
| --- | --- | --- | --- | --- | --- | --- |
| **PM_2.5_ exposure** | 1.17 | 1.13-1.21 | 1.08 | 1.06-1.10 | 1.49 | 1.36-1.63 |
| **Year of birth** |  |  |  |  |  |  |
| 2009 | Ref |  |  |  |  |  |
| 2010 | 0.92 | 0.84-1.00 | 0.92 | 0.84-1.00 | 0.92 | 0.84-1.00 |
| 2011 | 0.90 | 0.82-0.98 | 0.90 | 0.82-0.98 | 0.90 | 0.82-0.98 |
| 2012 | 0.95 | 0.87-1.03 | 0.95 | 0.87-1.03 | 0.95 | 0.87-1.03 |
| 2013 | 1.14 | 1.05-1.24 | 1.14 | 1.05-1.24 | 1.14 | 1.05-1.24 |
| 2014 | 1.12 | 1.03-1.22 | 1.12 | 1.03-1.22 | 1.12 | 1.03-1.22 |
| 2015 | 1.23 | 1.14-1.34 | 1.23 | 1.14-1.34 | 1.23 | 1.14-1.34 |
| 2016 | 1.40 | 1.28-1.51 | 1.39 | 1.28-1.51 | 1.39 | 1.28-1.51 |
| 2017 | 1.47 | 1.35-1.60 | 1.47 | 1.35-1.60 | 1.47 | 1.35-1.60 |
| 2018 | 1.48 | 1.36-1.60 | 1.48 | 1.36-1.60 | 1.48 | 1.36-1.60 |
| **Season birth** |  |  |  |  |  |  |
| Autumn | Ref |  |  |  |  |  |
| Winter | 0.99 | 0.94-1.04 | 0.99 | 0.94-1.04 | 0.99 | 0.94-1.04 |
| Spring | 1.10 | 1.04-1.15 | 1.10 | 1.04-1.15 | 1.10 | 1.04-1.15 |
| Summer | 1.13 | 1.08-1.19 | 1.13 | 1.08-1.19 | 1.13 | 1.08-1.19 |
| **Occupation** |  |  |  |  |  |  |
| High | Ref |  |  |  |  |  |
| Middle | 1.09 | 1.03-1.16 | 1.09 | 1.03-1.16 | 1.09 | 1.03-1.16 |
| Low | 1.10 | 1.03-1.17 | 1.10 | 1.03-1.17 | 1.10 | 1.03-1.17 |
| Unemployed | 1.08 | 0.76-1.53 | 1.08 | 0.76-1.53 | 1.08 | 0.76-1.53 |
| NA | 1.02 | 0.95-1.09 | 1.02 | 0.95-1.09 | 1.02 | 0.95-1.09 |
| **Mother origin country** |  |  |  |  |  |  |
| UK | Ref |  |  |  |  |  |
| No-UK | 0.89 | 0.85-0.94 | 0.89 | 0.85-0.94 | 0.89 | 0.85-0.94 |

*^a^ Effect estimate expressed per interquartile range (IQR) increase
^b^ Effect estimate expressed per 1-unit increase
^c^ Effect estimate expressed per 5-unit increase*

**Table S6: Negative Binomial Regression Models Results for Amoxicillin Dispensing**

|  | **aIRRs^a^** | **95% CI** | **aIRRs ^b^** | **95% CI** | **aIRRs^c^** | **95% CI** |
| --- | --- | --- | --- | --- | --- | --- |
| **PM_2.5_ exposure** | 1.11 | 1.10-1.12 | 1.06 |  | 1.32 | 1.28-1.35 |
| **Year of birth** |  |  |  |  |  |  |
| 2009 | ref |  |  |  |  |  |
| 2010 | 0.91 | 0.89-0.93 | 0.91 | 0.89-0.93 | 0.91 | 0.89-0.93 |
| 2011 | 0.91 | 0.89-0.93 | 0.91 | 0.89-0.93 | 0.91 | 0.89-0.93 |
| 2012 | 0.87 | 0.85-0.89 | 0.87 | 0.85-0.89 | 0.87 | 0.85-0.89 |
| 2013 | 0.81 | 0.80-0.83 | 0.81 | 0.80-0.83 | 0.81 | 0.80-0.83 |
| 2014 | 0.77 | 0.75-0.79 | 0.77 | .075-0.79 | 0.77 | 0.75-0.79 |
| 2015 | 0.75 | 0.73-0.76 | 0.75 | 0.73-0.76 | 0.75 | 0.73-0.76 |
| 2016 | 0.76 | 0.75-0.78 | 0.76 | 0.75-0.78 | 0.76 | 0.75-0.78 |
| 2017 | 0.71 | 0.69-0.72 | 0.71 | 0.69-0.72 | 0.71 | 0.69-0.72 |
| 2018 | 0.65 | 0.64-0.67 | 0.65 | 0.64-0.67 | 0.65 | 0.64-.67 |
| **Season birth** |  |  |  |  |  |  |
| Autumn | ref |  |  |  |  |  |
| winter | 1.13 | 1.11-1.15 | 1.13 | 1.11-1.15 | 1.13 | 1.11-1.15 |
| Spring | 1.31 | 1.30-1.34 | 1.32 | 1.30-1.34 | 1.32 | 1.30-1.34 |
| Summer | 1.22 | 1.20-1.23 | 1.22 | 1.20-1.23 | 1.22 | 1.20-1.23 |
| **Occupation** |  |  |  |  |  |  |
| High |  |  |  |  |  |  |
| Middle | 1.15 | 1.13-1.17 | 1.15 | 1.13-1.17 | 1.15 | 1.13-1.17 |
| Low | 1.21 | 1.19-1.24 | 1.21 | 1.19-1.24 | 1.21 | 1.19-1.24 |
| Unemployed | 1.27 | 1.15-1.40 | 1.27 | 1.15-1.40 | 1.27 | 1.15-1.40 |
| NA | 1.19 | 1.17-1.22 | 1.19 | 1.17-1.22 | 1.19 | 1.17-1.22 |
| **Mother origin country** |  |  |  |  |  |  |
| UK | ref |  |  |  |  |  |
| No-UK | 0.79 | 0.78-0.80 | 0.79 | 0.78-0.80 | 0.79 | 0.78-0.80 |

*^a^ Effect estimate expressed per interquartile range (IQR) increase
^b^ Effect estimate expressed per 1-unit increase
^c^ Effect estimate expressed per 5-unit increase*

**Table S7: Negative Binomial Regression Models Results for Phenoxymethylpenicillin Dispensing**

|  | **aIRRs^a^** | **95% CI** | **aIRRs ^b^** | **95% CI** | **aIRRs^c^** | **95% CI** |
| --- | --- | --- | --- | --- | --- | --- |
| **PM_2.5_ exposure** | 1.19 | 1.14-1.23 | 1.09 | 1.07- 1.11 | 1.54 | 1.40-1.70 |
| **Year of birth** |  |  |  |  |  |  |
| 2009 | ref |  |  |  |  |  |
| 2010 | 0.89 | 0.81-0.98 | 0.89 | 0.81-0.98 | 0.89 | 0.81-0.98 |
| 2011 | 0.92 | 0.82-1.02 | 0.92 | 0.82-1.02 | 0.92 | 0.82-1.02 |
| 2012 | 0.97 | 0.88-1.06 | 0.97 | 0.88-1.06 | 0.97 | 0.88-1.06 |
| 2013 | 1.17 | 1.06-1.29 | 1.17 | 1.06-1.29 | 1.17 | 1.06-1.29 |
| 2014 | 1.13 | 1.03-1.24 | 1.13 | 1.03-1.24 | 1.13 | 1.03-1.24 |
| 2015 | 1.25 | 1.14-1.37 | 1.25 | 1.14-1.37 | 1.25 | 1.14-1.37 |
| 2016 | 1.39 | 1.27-1.53 | 1.39 | 1.27-1.53 | 1.39 | 1.27-1.53 |
| 2017 | 1.50 | 1.36-1.65 | 1.50 | 1.36-1.65 | 1.50 | 1.36-1.65 |
| 2018 | 1.49 | 1.35-1.63 | 1.49 | 1.35-1.63 | 1.49 | 1.35-1.63 |
| **Season birth** |  |  |  |  |  |  |
| Autumn | ref |  |  |  |  |  |
| Winter | 0.98 | 0.93-1.04 | 0.98 | 0.93-1.04 | 0.98 | 0.93-1.04 |
| Spring | 1.09 | 1.03-1.16 | 1.09 | 1.03-1.16 | 1.09 | 1.03-1.16 |
| Summer | 1.12 | 1.05-1.18 | 1.12 | 1.05-1.18 | 1.12 | 1.05-1.18 |
| **Occupation** |  |  |  |  |  |  |
| High | ref |  |  |  |  |  |
| Middle | 1.07 | 0.99-1.14 | 1.07 | 0.99-1.14 | 1.07 | 0.99-1.14 |
| Low | 1.07 | 0.99-1.15 | 1.07 | 0.99-1.15 | 1.07 | 0.99-1.15 |
| Unmployed | 0.94 | 0.67-1.33 | 0.94 | 0.67-1.33 | 0.94 | 0.67-1.33 |
| NA | 1.02 | 0.94-1.11 | 1.02 | 0.94-1.11 | 1.02 | 0.94-1.11 |
| **Mother origin country** |  |  |  |  |  |  |
| UK | ref |  | ref |  |  |  |
| No-UK | 0.99 | 0.93-1.06 | 0.99 | 0.93-1.06 | 0.99 | 0.93-1.06 |

*^a^ Effect estimate expressed per interquartile range (IQR) increase
^b^ Effect estimate expressed per 1-unit increase
^c^ Effect estimate expressed per 5-unit increase*
